# Genital Schistosoma DNA detection and cervical abnormalities among symptomatic women in Mabalako, Democratic Republic of the Congo: a cross-sectional study

**DOI:** 10.64898/2026.12.01.26369363

**Authors:** Jean-Louis Mumbere Katembo, John Kamwina Kebela, Patrick Kahindo Muyayalo, Mamy Ngole, Mudogo Virima, Georges Mvumbi Lelo, Bienvenu Massamba Lebwaze, Raphael Bulakali Chirimwami, Johan G. L. Verheyden, Jérôme Boissier, Celestin Nzanzu Mudogo

## Abstract

Female genital schistosomiasis is difficult to investigate when clinical and laboratory findings disagree. We conducted a facility-based cross-sectional study among 107 symptomatic adult women in the Mabalako Health Zone, North Kivu, Democratic Republic of the Congo. Participants underwent urine dipstick testing, digital colposcopy, cervical cytology and conventional cervical Dra1 PCR. Directed biopsies were obtained from 44 women with abnormal colposcopy. Cervical Dra1 PCR was positive by the study’s band criterion in 22/107 women (20.6%, 95% Wilson confidence interval: 14.0-29.2%). Positivity was similar in women with normal and abnormal colposcopy (20.6% [13/63] and 20.5% [9/44], respectively; Fisher’s exact p = 1.000). Observed agreement was 55.1% and Cohen’s kappa was -0.002. No schistosome eggs were visualized in 107 cytology specimens or 44 biopsies. Cervical epithelial abnormalities were documented by cytology and histopathology. PCR positivity increased with dipstick blood grade, from 13.8% (9/65) in women without dipstick blood to 75.0% (3/4) at the highest grade (exploratory trend test, p = 0.008), although the latter group comprised only four women. The results document discordance between cervical Dra1 PCR and clinical or morphological findings. Paired evaluation of genital and urinary specimens in future studies could help establish how these findings should inform investigation of possible female genital schistosomiasis.

**Key findings:**

- Cervical Dra1 PCR was positive in 22 of 107 symptomatic women.
- PCR positivity was similar with normal and abnormal colposcopy.
- No schistosome eggs were seen in 107 cytology specimens or 44 biopsies.

**Graphical abstract:** 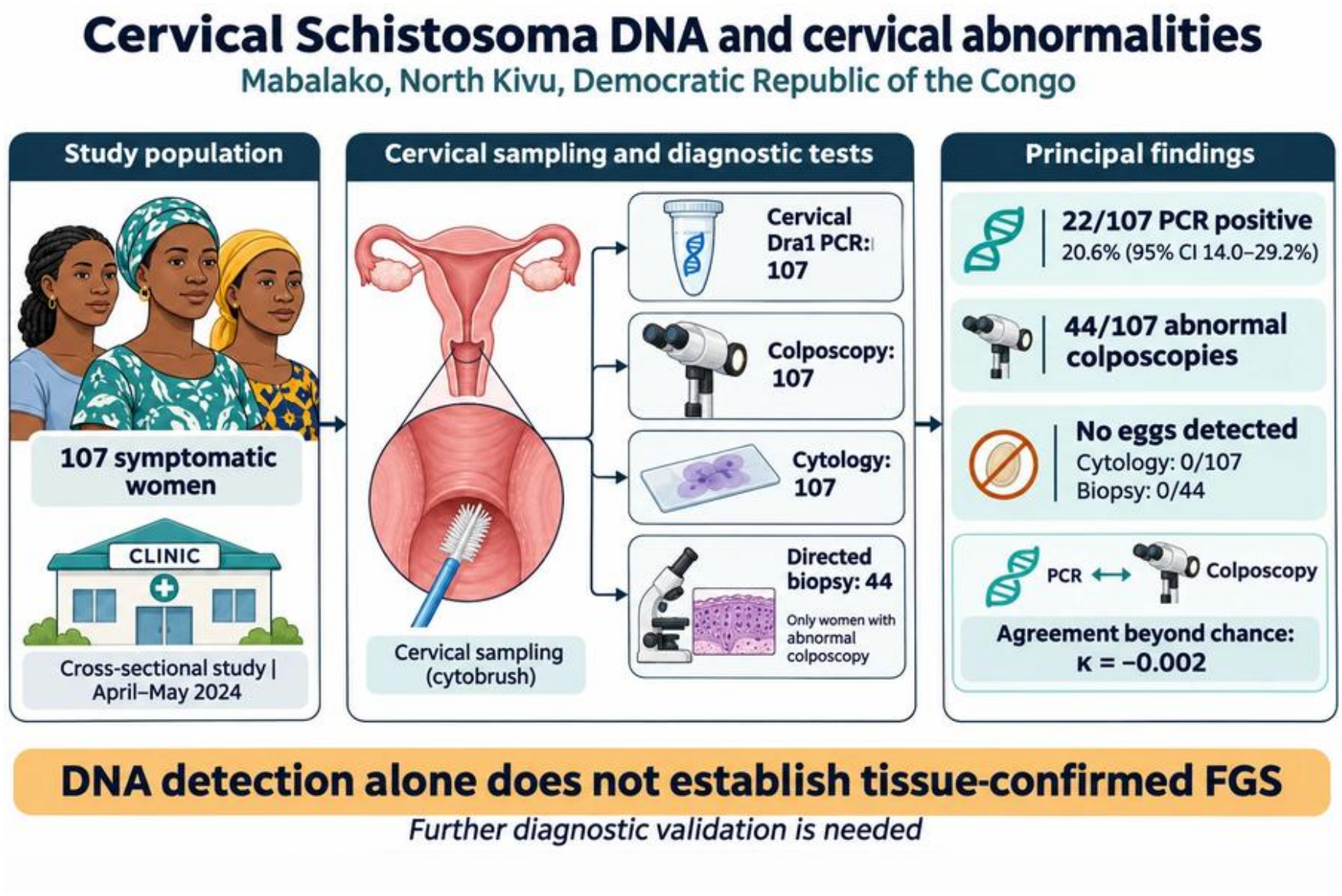

## 1. Introduction

Schistosomiasis is a major water-borne parasitic disease caused by blood flukes of the genus Schistosoma, affecting more than 240 million people globally, with over 90% of those requiring preventive chemotherapy residing in sub-Saharan Africa (WHO, 2026). Among human-pathogenic species, *Schistosoma haematobium* is an etiological agent of urogenital schistosomiasis. While urinary tract morbidity is extensively characterized, gynecological sequelae—collectively defined as female genital schistosomiasis (FGS)—remain profoundly neglected and underdiagnosed in routine primary healthcare (Alshoabi et al., 2026; Wall et al., 2026). Current estimates indicate that approximately 56 million women and girls in sub-Saharan Africa live with FGS (WHO, 2026). Genital involvement also occurs in males. Male genital schistosomiasis is a recognized manifestation of urogenital schistosomiasis (Kayuni et al., 2019).

Following percutaneous penetration by freshwater cercariae and maturation within the hepatic portal system, adult *S. haematobium* worm pairs migrate to the perivesical and uterovaginal venous plexuses, where gravid females deposit terminal-spined eggs (Gryseels et al., 2006; Le et al., 2015). Although a fraction of ova traverses the bladder mucosa and is excreted in urine, substantial numbers become entrapped in pelvic tissues, particularly the uterine cervix, vagina, vulva, fallopian tubes, and ovaries (Shukla et al., 2023; Sturt et al., 2023; Anchang-Kimbi et al., 2026). Tissue-entrapped ova elicit a chronic T-helper 2-mediated granulomatous inflammatory response dominated by eosinophils, macrophages, epithelioid cells, and multinucleated giant cells, progressively culminating in stromal fibrosis, neoangiogenesis, and mucosal friability (Sturt et al., 2023; Anchang-Kimbi et al., 2026).

In the Democratic Republic of the Congo (DRC), the epidemiological burden of neglected tropical diseases (NTDs) remains substantial, yet contemporary subnational data on FGS are critically scarce, particularly in the eastern provinces (Madinga et al., 2015; Nigo et al., 2021). The rural Mabalako Health Zone in North Kivu Province encompasses dense freshwater river networks and agricultural wetlands where daily livelihood and domestic activities—including farming, fishing, bathing, and laundry—chronically expose women to infested waters (Ngwenya, 2016; Lamberti et al., 2024). Clinically, FGS manifests with non-specific symptoms such as malodorous leukorrhea, vulvar pruritus, dyspareunia, intermenstrual spotting, post-coital bleeding, and chronic pelvic pain (Ngwenya, 2016; Krentel and Steben, 2021; Lamberti et al., 2024). Because these symptoms closely mimic common sexually transmitted infections (STIs) and non-specific cervicitis, affected women in resource-constrained clinics frequently receive repeated syndromic antibiotic or antifungal regimens without antiparasitic treatment (Søfteland et al., 2024; Lamberti et al., 2026b; Sturt et al., 2026).

Unrecognized FGS carries severe reproductive and public health consequences, including secondary infertility, ectopic pregnancy, spontaneous abortion, and adverse birth outcomes (Swai et al., 2006; Aminu et al., 2014). Moreover, schistosome-induced mucosal breaches and local recruitment of CD4+ T-lymphocytes and macrophages may increase susceptibility to human immunodeficiency virus (HIV) acquisition (Kjetland et al., 2006; Kjetland et al., 2012; Zirimenya et al., 2020). Concurrently, growing epidemiological evidence suggests potential synergistic interactions between chronic FGS-associated cervical inflammation, high-risk human papillomavirus (HPV) persistence, and cervical intraepithelial neoplasia (CIN) (Rafferty et al., 2021; Marchese et al., 2023; Lamberti et al., 2026a).

Field diagnosis of FGS poses formidable methodological challenges. Conventional urine filtration microscopy exhibits poor sensitivity for isolated genital lesions, as ova are frequently sequestered in cervical stroma without concomitant urinary shedding (Mbwanji et al., 2024; Søfteland et al., 2024). Cervical cytology has high specificity when characteristic ova are visualized, but very low sensitivity (Pillay et al., 2016). Directed cervical biopsy with histopathological examination remains the traditional tissue reference for demonstrating granulomas and calcified or viable eggs, yet it is invasive, prone to focal sampling error, and unsuitable for population-level screening (Poggensee et al., 2001; Zirimenya et al., 2020). In contrast, PCR can detect schistosome DNA in cervicovaginal specimens (Sturt et al., 2020), and Dra1 is a tandem-repeat target associated with *S. haematobium* (Hamburger et al., 2001). Simultaneously, digital colposcopy guided by the World Health Organization (WHO) FGS pocket atlas enables non-invasive identification of characteristic mucosal patterns, including grainy sandy patches, homogeneous yellowish patches, rubbery papules, and abnormal reticular blood vessels (WHO, 2015; Sturt et al., 2023).

To date, no universal diagnostic gold standard has been established for field deployment in endemic settings (Sturt et al., 2026), and, to our knowledge, simultaneous multimodal evaluation combining Dra1 PCR, digital colposcopy, liquid-based cytology, and targeted histopathology has not been reported in the DRC. Therefore, this study aimed to determine the positivity rate of *S. haematobium* Dra1 PCR and characterize colposcopic, cytological, and histopathological findings among symptomatic women in the Mabalako Health Zone, while exploring cross-modality diagnostic concordance.

## 2. Materials and Methods

### 2.1. Study Design, Period, and Setting

A facility-based descriptive cross-sectional study with exploratory concordance analyses was conducted between April 15 and May 22, 2024, in the rural Mabalako Health Zone, North Kivu Province, eastern DRC. Mabalako is characterized by extensive hydrographic networks and agricultural communities reliant on surface water, representing a recognized endemic focus for urogenital schistosomiasis (Madinga et al., 2015; PNLMTN, 2016).

### 2.2. Study Population and Eligibility Criteria

The target population consisted of adult women residing in the Mabalako Health Zone for at least 12 consecutive months who attended partner health facilities for gynecological consultations, family planning, or primary healthcare. Women were eligible if they presented with at least one clinical symptom suggestive of FGS—defined as abnormal malodorous vaginal discharge (leukorrhea), intermenstrual spotting, post-coital bleeding, dyspareunia, vulvar pruritus or burning, hematuria, genital ulcerations, hypogastric pelvic pain, or vulvar nodules—and provided written informed consent. Exclusion criteria were pregnancy, active massive uterine hemorrhage precluding speculum examination, oral praziquantel therapy within the preceding 6 months, or prior total hysterectomy. Participants enrolled in the study were aged 21–62 years.

### 2.3. Sample Size Determination and Sampling

The minimum required sample size was calculated using Cochran’s single-proportion formula, n=Z^2^p(1 − p)/d^2^, assuming a 95% confidence level (Z = 1.96), an expected baseline prevalence of p = 0.05 (given the absence of prior FGS prevalence data in Mabalako), and an absolute precision of d = 0.05, yielding a minimum target of 73 participants. Convenience sampling was conducted across four accessible health areas with stable security conditions (Mabalako, Aloya, Lubena, and Metale). Out of 125 symptomatic women screened for eligibility, 18 were excluded (13 for residence < 12 months, 3 for active heavy uterine bleeding, 1 for declining consent, and 1 for recent praziquantel intake), resulting in a final enrolled cohort of 107 women (Figure 1).

**Figure 1.**
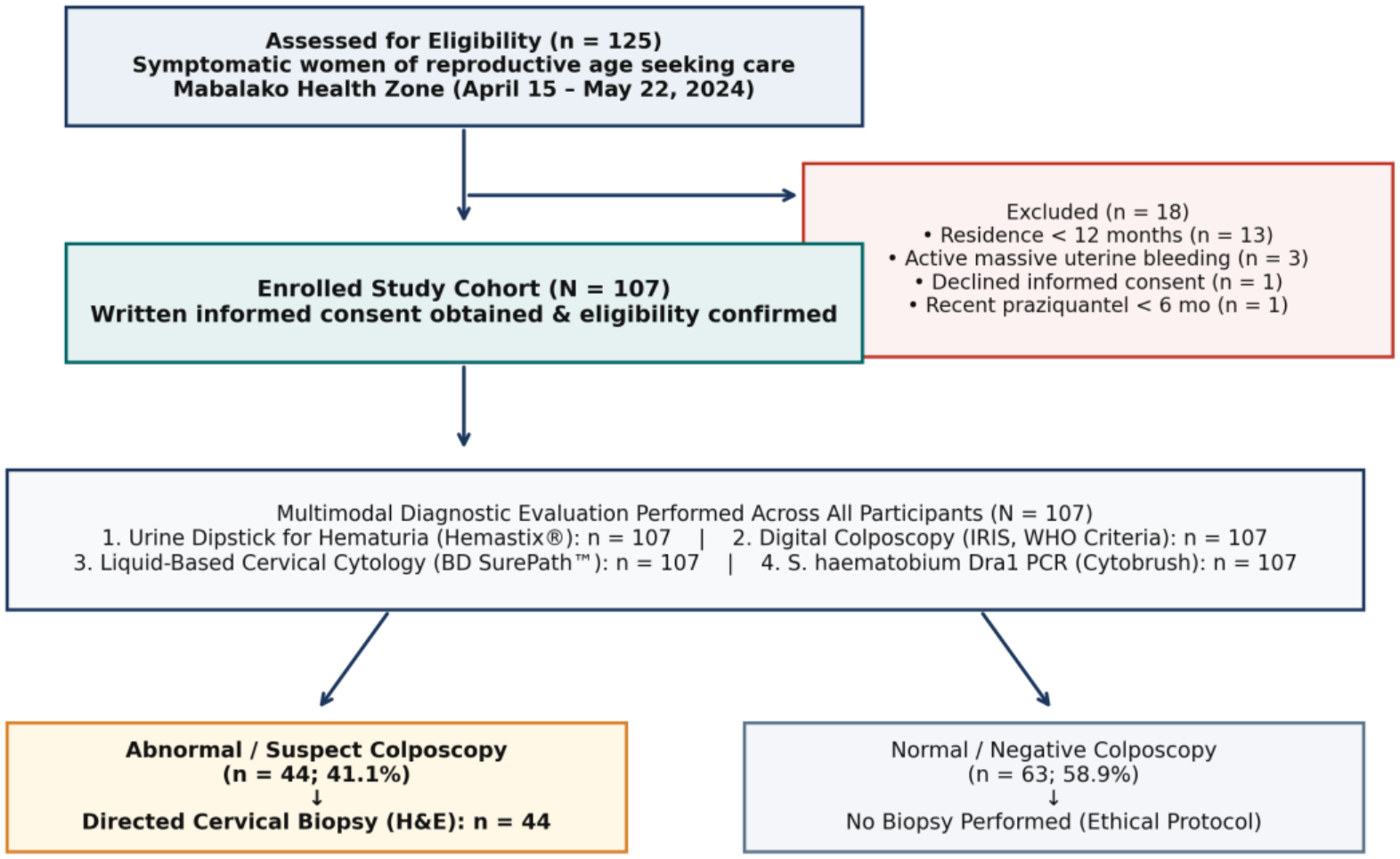
Screening and enrolment of participants in Mabalako.

### 2.4. Clinical Examination and Specimen Collection

Following written informed consent, trained study clinicians administered a structured questionnaire capturing sociodemographic variables, freshwater exposure, sanitation access, and urogenital symptoms. Fresh midstream urine samples were tested immediately using Hemastix® reagent strips (Siemens Healthineers, Ref. 2816A) to detect micro- and macroscopic hematuria (graded semi-quantitatively as negative, 1+, 2+, or 3+).

During sterile speculum examination, two sequential endocervical and ectocervical samples were collected using endocervical cytobrushes before applying acetic acid or Lugol’s iodine. Each brush head was immediately immersed in a separate vial of BD SurePath™ liquid-based preservative fluid (Becton Dickinson, USA): the first vial was dedicated to cytological processing, and the second was allocated to molecular analysis. Subsequently, digital colposcopy was performed using an IRIS portable digital colposcope (Liger Medical, USA) to inspect the cervix and vaginal fornices for WHO-defined FGS lesions, specifically grainy sandy patches, homogeneous yellowish patches, rubbery papules, abnormal circular/reticular blood vessels, and contact bleeding (Kjetland et al., 2012). In strict adherence to clinical ethics guidelines, directed punch biopsies (Tischler biopsy forceps) fixed in 10% neutral buffered formalin were obtained exclusively from participants exhibiting colposcopic abnormalities (n = 44).

Individual symptoms and colposcopic signs were consolidated across all three recording fields for each modality. Obvious spelling variants were harmonized, and each participant was counted once per symptom or sign. Blank additional fields indicated no additional recorded finding. Individual signs were non-mutually exclusive; the binary concordance analysis used the recorded normal or abnormal appearance.

### 2.5. Laboratory Processing and Diagnostic Criteria

Liquid-Based Cervical Cytology: The first BD SurePath™ specimen was processed at the Department of Anatomical Pathology (University Clinics of Kinshasa) by cytocentrifugation (Cytospin) to prepare glass slides, and stained using the standard Papanicolaou method. Slides were examined under an Olympus CX23 light microscope and classified according to the 2014 Bethesda System as negative for intraepithelial lesion or malignancy (NILM), atypical squamous cells of undetermined significance (ASC-US), atypical squamous cells—cannot exclude HSIL (ASC-H), low-grade squamous intraepithelial lesion (LSIL), or high-grade squamous intraepithelial lesion (HSIL), alongside systematic screening for Schistosoma ova.

Histopathological Examination: Formalin-fixed cervical biopsies (n = 44) were paraffin-embedded, sectioned at 4 μm, stained with hematoxylin and eosin (H&E), and independently evaluated by senior pathologists using an Olympus CX23 microscope. Diagnostic evaluation assessed surface epithelial dysplasia (classified as normal, subacute cervicitis, low-grade CIN [CIN 1], high-grade CIN [CIN 2/3], or a separate recorded category labeled carcinoma in situ) as well as stromal bilharzial granulomas and viable or calcified schistosome ova.

The biopsy data are reported using the original recorded categories. In the WHO two-tier framework, squamous carcinoma in situ is encompassed by HSIL/CIN 3 (WHO Classification of Tumours Editorial Board, 2020). The tabulation lists eight CIN 2/3 cases and three cases coded separately as carcinoma in situ. Comparison with the original pathology reports is required before harmonizing the case classifications.

Molecular Detection (Dra1 PCR): The molecular biology experiments were conducted at the Laboratory of Human Genetics, Faculty of Medicine, University of Kinshasa. Genomic DNA was extracted from the second BD SurePath™ cervical specimen using QIAamp DNA Mini Kits (QIAGEN, Hilden, Germany) according to the manufacturer’s protocol. Conventional endpoint PCR targeted the Dra1 tandem-repeat target associated with *S. haematobium* using the two oligonucleotides recorded for the assay (5’-GATCTCACCTATCAGACGAAAC-3’) and (5’-TCACAACGATACGACCAAC-3’) primers. Each PCR run included a positive control and a nuclease-free water negative control. The positive control consisted of DNA extracted from adult *Schistosoma haematobium* worms recovered from experimentally infected hamsters. The extracted control DNA, prepared using the QIAGEN DNeasy Blood & Tissue Kit protocol, was provided by the IHPE laboratory through Jérôme Boissier. Amplicons were resolved on 1% agarose gels stained with GelRed and visualized under UV transillumination; samples exhibiting a distinct 121-bp band were scored positive.

Positivity was assigned from the expected-size gel band. The manuscript records the run-level controls above. It does not document independent confirmation of amplicon identity by sequencing or a second assay. The molecular results are therefore reported as Dra1 PCR positivity based on the study’s band criterion.

### 2.6. Ethical Approval and Statistical Analysis

The study protocol received ethical approval from the Ethics Committee of the School of Public Health, University of Kinshasa (Approval No. ESP/CE/197B/2024, with annual renewal). All adult participants provided written informed consent. All Dra1 PCR-positive women were offered single-dose oral praziquantel (40 mg/kg) per national guidelines, and participants diagnosed with high-grade cytological or histopathological lesions were referred to gynecological oncology services.

Data were entered into Microsoft Excel 2021. Statistical analyses were performed in Python 3.13.5 using SciPy 1.17.0 and statsmodels 0.14.6, with exact enumeration of fixed-margin contingency tables for the Fisher–Freeman–Halton tests. Categorical variables were summarized as frequencies and percentages, with 95% confidence intervals (CIs) computed via the Wilson score method. Diagnostic concordance between dichotomized digital colposcopy (normal vs. abnormal) and Dra1 PCR (negative vs. positive) was quantified using overall percentage agreement and Cohen’s kappa (κ) statistic. Exploratory associations were evaluated using two-sided Fisher’s exact tests (symptom presence versus absence, binary colposcopy and any versus no dipstick blood) or the Fisher–Freeman–Halton exact test (cytology and histopathology). Individual colposcopic signs were summarized descriptively because findings could overlap. For ordinal dipstick blood grade, an asymptotic linear-by-linear association test used scores of 0, 1, 2 and 3. All p-values are exploratory and were not adjusted for multiple comparisons. Reporting follows the STROBE guideline for cross-sectional studies.

## 3. Results

### 3.1. Sociodemographic and Clinical Characteristics

The analysis included 107 symptomatic women aged 21–62 years (median 40 years). Eighty-seven (81.3%) were aged 31–50 years. Leukorrhea was reported by 60 women (56.1%), vulvar pruritus by 28 (26.2%), micturition pain by 27 (25.2%), menorrhagia by 13 (12.1%), hypogastric pain by seven (6.5%), recurrent spontaneous abortion by six (5.6%), post-coital bleeding by four (3.7%) and dyspareunia by three (2.8%). Participants could report multiple symptoms (Table 2 and Figure 2A).

**Table 1.** Distribution of *Schistosoma haematobium* Dra1 PCR status according to digital colposcopy and liquid-based cervical cytology findings (N = 107).

| **Diagnostic Modality / Finding** | **Dra1 PCR Negative<br>n (%)** | **Dra1 PCR Positive<br>n (%)** | **Total<br>n (% of N)** | **p-value\*** |
|---|---|---|---|---|
| **Digital colposcopy (binary)** |  |  |  | 1.000 |
| **Normal appearance** | 50 (79.4%) | 13 (20.6%) | 63 (58.9%) |  |
| **Abnormal appearance** | 35 (79.5%) | 9 (20.5%) | 44 (41.1%) |  |
| **Individual abnormal signs (non-exclusive)** |  |  |  |  |
| **Grainy sandy patches** | 23 (82.1%) | 5 (17.9%) | 28 (26.2%) |  |
| **Homogeneous yellowish patches** | 10 (83.3%) | 2 (16.7%) | 12 (11.2%) |  |
| **Abnormal blood vessels** | 5 (83.3%) | 1 (16.7%) | 6 (5.6%) |  |
| **Rubbery papules** | 1 (50.0%) | 1 (50.0%) | 2 (1.9%) |  |
| **Cervical Cytology (Bethesda 2014)** |  |  |  | 0.306 |
| **NILM (Negative)** | 47 (82.5%) | 10 (17.5%) | 57 (53.3%) |  |
| **LSIL** | 20 (80.0%) | 5 (20.0%) | 25 (23.4%) |  |
| **ASC-US** | 8 (57.1%) | 6 (42.9%) | 14 (13.1%) |  |
| **HSIL** | 7 (87.5%) | 1 (12.5%) | 8 (7.5%) |  |
| **ASC-H** | 3 (100.0%) | 0 (0.0%) | 3 (2.8%) |  |
| **Total Cohort** | 85 (79.4%) | 22 (20.6%) | 107 (100.0%) |  |

PCR status is shown as a row percentage; total is shown as a percentage of the cohort. \*Two-sided Fisher's exact test for binary colposcopy; Fisher–Freeman–Halton exact test for cytology. Individual abnormal signs are non-mutually exclusive and are summarized descriptively; no omnibus p-value is calculated across these overlapping categories.

**Table 2.**
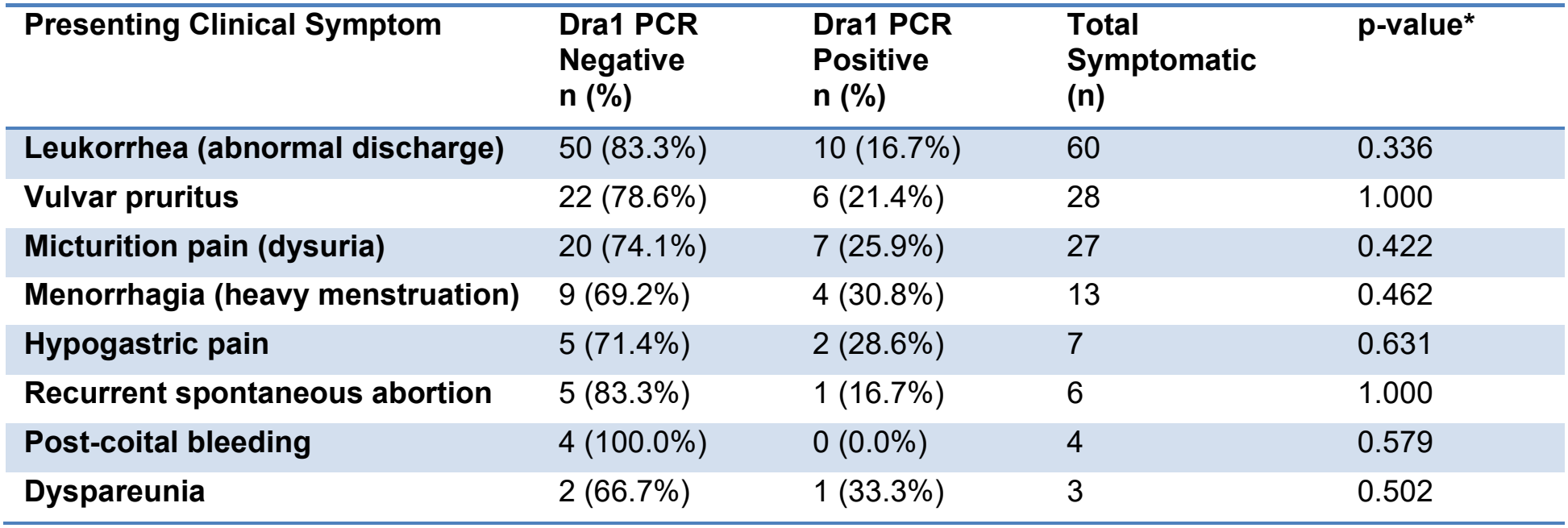
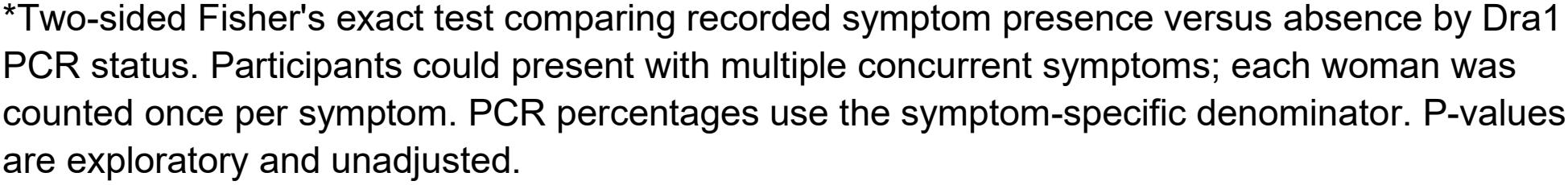
Exploratory analysis of presenting urogenital symptoms according to *Schistosoma haematobium* Dra1 PCR status (N = 107).

**Figure 2.**
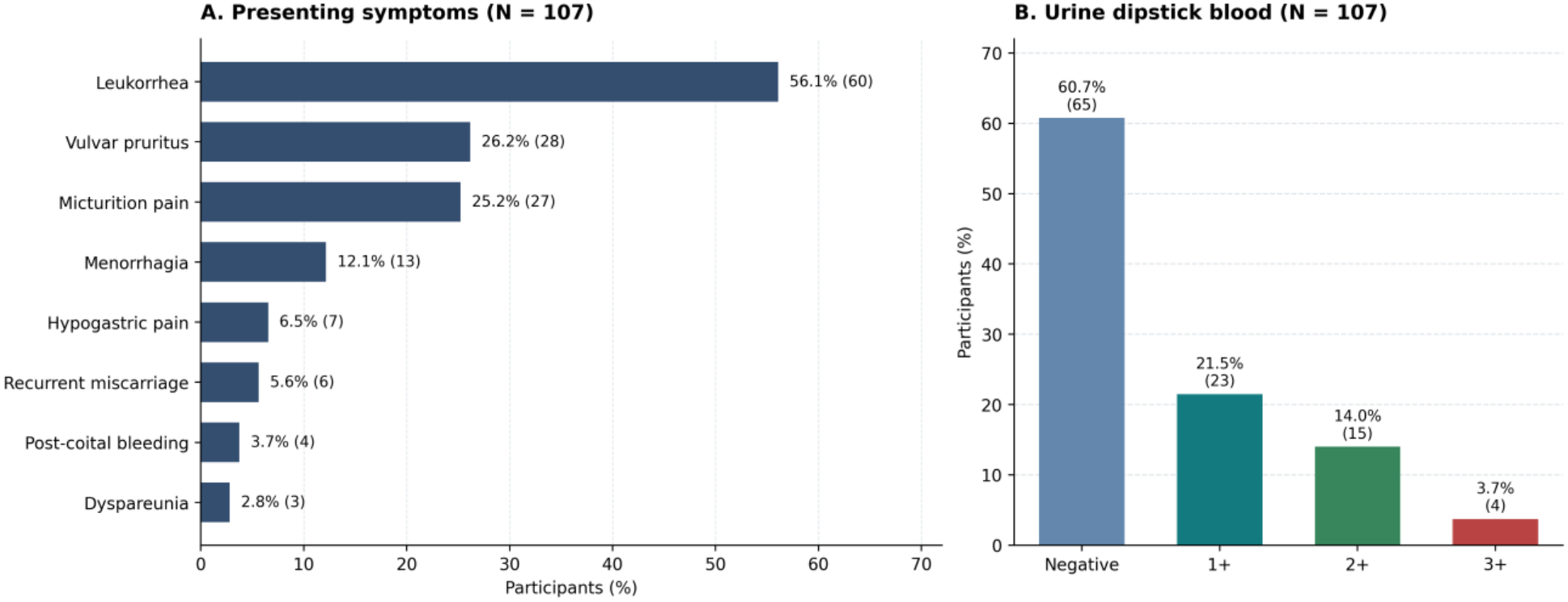
Clinical presentation and urinalysis profile of the study cohort (N = 107). (A) Frequency of presenting gynecological and urinary symptoms (participants could report multiple symptoms). (B) Distribution of dipstick hematuria intensity measured via Hemastix®.

The urine dipstick result was negative in 65/107 women (60.7%). Positive results comprised 1+ in 23/107 (21.5%), 2+ in 15/107 (14.0%) and 3+ in 4/107 (3.7%) (Figure 2B).

### 3.2. Molecular, Colposcopic, Cytological, and Histopathological Findings

Overall, *S. haematobium* Dra1 PCR was positive in 20.6% of participants (22/107; 95% Wilson CI: 14.0–29.2%). On digital colposcopy, 58.9% (63/107) of women exhibited a normal cervical appearance, whereas 41.1% (44/107) presented one or more colposcopic abnormalities. Grainy sandy patches were the most frequently recorded finding (26.2%; 28/107), followed by homogeneous yellowish patches (11.2%; 12/107), abnormal blood vessels (5.6%; 6/107), and rubbery papules (1.9%; 2/107). Three women exhibited multiple signs, resulting in 48 abnormal findings among 44 women (Figure 3A and Table 1).

**Figure 3.**
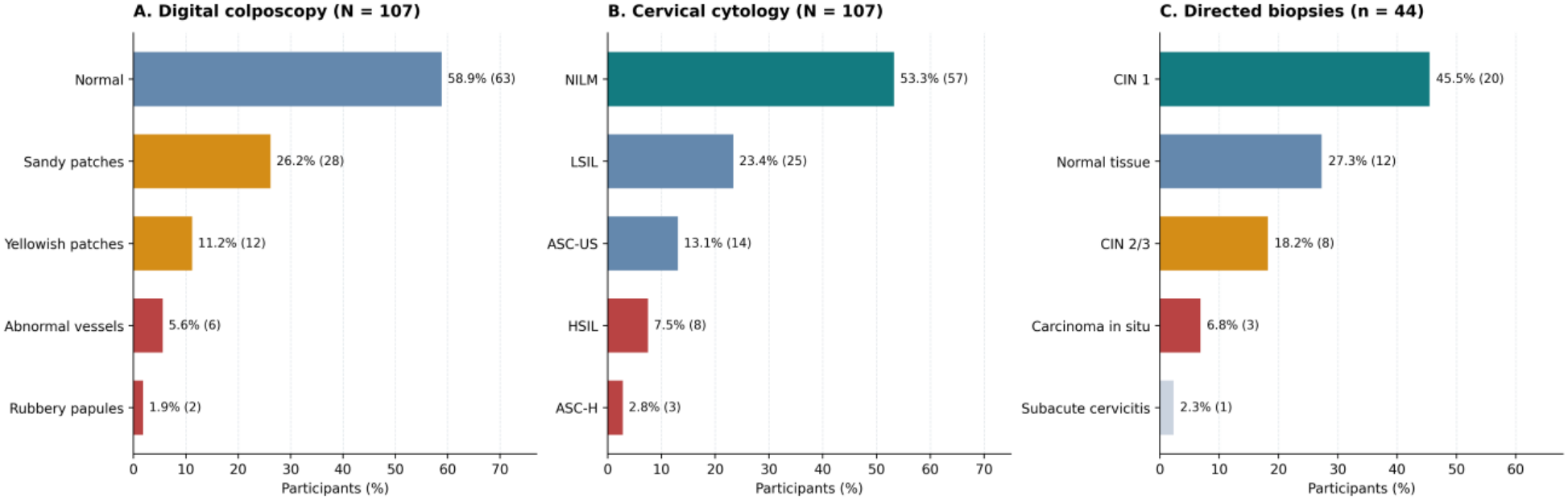
Summary of morphological diagnostic findings across modalities. (A) Digital colposcopy findings according to WHO criteria (N = 107); individual abnormal findings are non-mutually exclusive, and three participants exhibited multiple signs. (B) Liquid-based Papanicolaou cytology results per the 2014 Bethesda classification (N = 107). (C) Histopathological diagnoses among women undergoing directed cervical biopsy (n = 44).

Cytology was negative for intraepithelial lesion or malignancy in 57/107 women (53.3%). Cervical epithelial abnormalities were recorded in 50/107 (46.7%), including 25 LSIL cases (23.4%). No schistosome eggs were visualized (Figure 3B and Table 1).

Among the 44 women with colposcopic abnormalities who underwent directed cervical biopsy, histopathological analysis revealed low-grade CIN (CIN 1) in 45.5% (20/44), high-grade CIN (CIN 2/3) in 18.2% (8/44), carcinoma in situ in 6.8% (3/44), subacute non-specific cervicitis in 2.3% (1/44), and normal cervical mucosa in 27.3% (12/44) (Figure 3C). Direct microscopic examination of H&E sections did not reveal intact or calcified schistosome eggs (0%).

### 3.3. Diagnostic Concordance and Exploratory Associations with Dra1 PCR

PCR positivity was 13/63 (20.6%) in women with normal colposcopy and 9/44 (20.5%) in those with abnormal colposcopy. Observed agreement was 59/107 (55.1%), Cohen’s κ was −0.002, and the two-sided Fisher exact p-value was 1.000. The overall association with cytological category was not statistically significant (Fisher–Freeman–Halton exact p = 0.306). None of the eight recorded symptoms showed a statistically significant association with PCR positivity (Table 2).

Cervical Dra1 PCR positivity by dipstick blood grade was 9/65 (13.8%) at grade 0, 6/23 (26.1%) at 1+, 4/15 (26.7%) at 2+ and 3/4 (75.0%) at 3+ (linear-by-linear trend test, p = 0.008; Table 3 and Figure 4A). Positivity was 13/42 (31.0%) with any dipstick blood and 9/65 (13.8%) with a negative dipstick (two-sided Fisher exact p = 0.049, exploratory).

**Table 3.** Association between *Schistosoma haematobium* Dra1 PCR status, urine dipstick hematuria intensity (N = 107), and histopathological diagnoses in biopsied women (n = 44).

| **Parameter / Diagnostic Category** | **Dra1 PCR Negative<br>n (%)** | **Dra1 PCR Positive<br>n (%)** | **Total<br>n (%)** | **p-value\*** |
|---|---|---|---|---|
| **Urine Dipstick Hematuria (Hemastix®, N = 107)** |  |  |  | 0.008 |
| **Negative (Absent)** | 56 (86.2%) | 9 (13.8%) | 65 (60.7%) |  |
| **1+** | 17 (73.9%) | 6 (26.1%) | 23 (21.5%) |  |
| **2+** | 11 (73.3%) | 4 (26.7%) | 15 (14.0%) |  |
| **3+** | 1 (25.0%) | 3 (75.0%) | 4 (3.7%) |  |
| **Subtotal (All Screened)** | 85 (79.4%) | 22 (20.6%) | 107 (100.0%) |  |
| **Cervical Biopsy Histopathology (n = 44)** |  |  |  | 0.422 |
| **Low-grade CIN (CIN 1)** | 14 (70.0%) | 6 (30.0%) | 20 (45.5%) |  |
| **Normal cervical tissue** | 10 (83.3%) | 2 (16.7%) | 12 (27.3%) |  |
| **High-grade CIN (CIN 2/3)** | 8 (100.0%) | 0 (0.0%) | 8 (18.2%) |  |
| **Carcinoma in situ** | 2 (66.7%) | 1 (33.3%) | 3 (6.8%) |  |
| **Subacute cervicitis** | 1 (100.0%) | 0 (0.0%) | 1 (2.3%) |  |
| **Subtotal (Biopsied Cohort)** | 35 (79.5%) | 9 (20.5%) | 44 (100.0%) |  |

The biopsy classifications are the categories in the study records. \*Asymptotic linear-by-linear association test for dipstick blood grade (scores 0–3); Fisher–Freeman–Halton exact test for histopathological categories. The analyses were exploratory.

**Figure 4.**
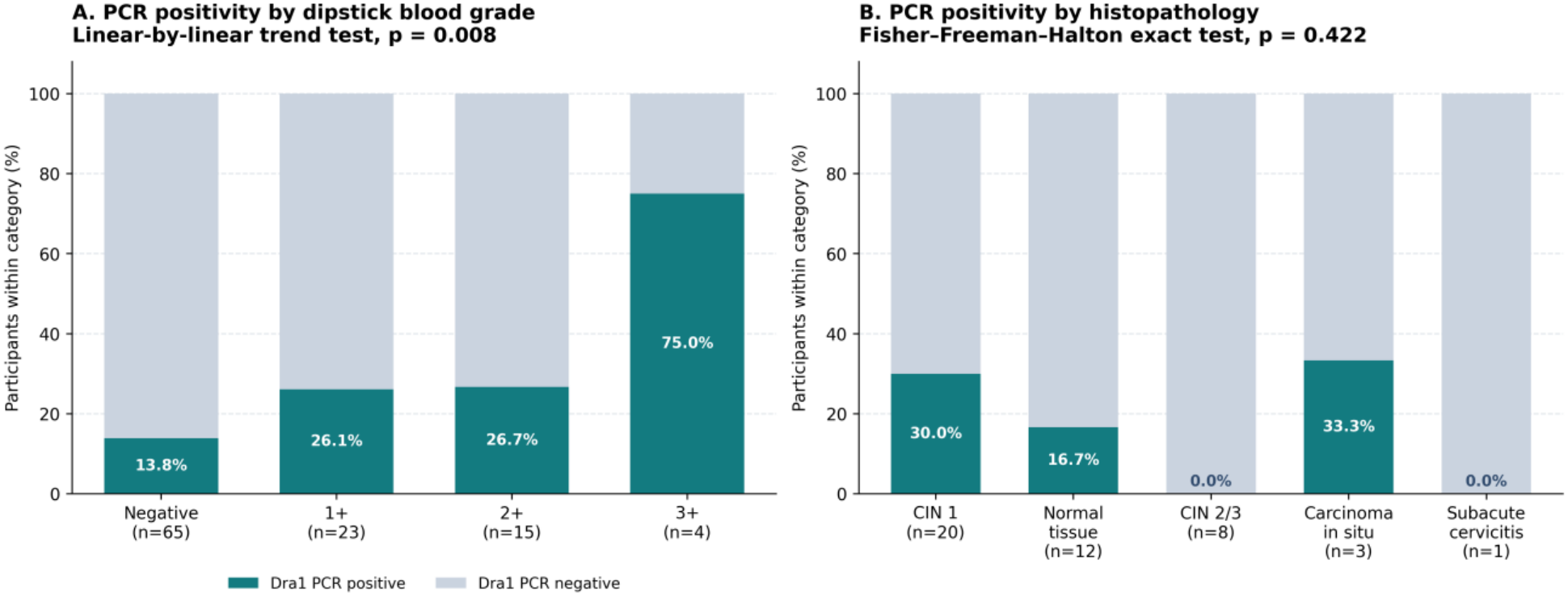
Cervical Dra1 PCR positivity by urine dipstick blood grade (A, N = 107) and histopathological category (B, n = 44).

Nine of the 44 biopsied women (20.5%) met the cervical Dra1 PCR band criterion. PCR positivity by histopathological category was 6/20 (30.0%) for CIN 1, 2/12 (16.7%) for normal tissue, 0/8 for CIN 2/3, 1/3 for records coded as carcinoma in situ and 0/1 for subacute cervicitis (Fisher–Freeman–Halton exact p = 0.422; Table 3 and Figure 4B).

## 4. Discussion

In this facility-based cohort of symptomatic women in eastern DRC, 20.6% met the study’s cervical Dra1 PCR band criterion. No genital eggs were visualized in the specimens examined.

Most women in the cohort were aged 31–50 years. Leukorrhea and vulvar pruritus were common and illustrate the overlap between possible FGS and other conditions seen in reproductive-health services (Mbwanji et al., 2024; Søfteland et al., 2024; Sturt et al., 2026).

Published estimates vary with study population, sampling and assay. In the community-based Zambian BILHIV study, real-time PCR detected Schistosoma DNA in 2.7% (14/527) of cervicovaginal lavage samples and 4.0% (24/603) of self-collected genital swabs (Sturt et al., 2020). Studies in Malawi and Madagascar illustrate the importance of these design differences (Randrianasolo et al., 2015; Lamberti et al., 2024). Cytobrush sampling has also been evaluated in Senegal (Sow et al., 2023).

The Mabalako assay used conventional endpoint PCR with agarose gel readout. The Zambian BILHIV study used internal transcribed spacer 2-based real-time PCR (Sturt et al., 2020). Endpoint gel detection may miss low-template specimens, so limited analytical sensitivity could have contributed to under-detection. The observed 20.6% (22/107) is the positivity proportion under the study’s assay conditions. Its direction and magnitude of bias relative to a validated comparator cannot be established without paired testing of the same specimens and consideration of assay specificity.

Among the 44 women who underwent directed cervical biopsy because of colposcopic abnormalities, 9 had a positive cervical Dra1 PCR result, and no schistosome eggs were seen in any of the 44 H&E examinations. No eggs were seen on cervical cytology either (0/107). The cytobrush sampled the cervical surface, whereas histology assessed thin sections from a selected tissue site. Sparse or focal stromal egg deposits could therefore have been missed if they lay outside the sampled site or below the tissue included in the examined sections. Research in Madagascar and Tanzania shows that genital egg detection varies with the sampled lesion and the method used to examine cervical tissue (Poggensee et al., 2001; Randrianasolo et al., 2015). Stromal eggs may also be poorly represented in exfoliative cytology specimens (Pillay et al., 2016).

The PCR signal could reflect parasite DNA in cervical secretions from a genital focus outside the biopsy site or from degraded parasite material. Carryover of parasite material from urine during genital sampling is another possible explanation (Sturt et al., 2020; Sturt et al., 2026). The study did not establish the source or viability of the DNA detected by PCR. Assay-related explanations, including contamination during processing and potential detection of related schistosomes, also remain possible (Lamberti et al., 2026b). These findings support reporting cervical Dra1 DNA detection and the absence of morphological confirmation.

Reported praziquantel use in the preceding six months was an exclusion criterion. More remote or unreported treatment could have influenced the findings, although this was not established. Antibodies, had they been measured, could have reflected past exposure and would not establish active infection or explain the cervical Dra1 signal (CDC, 2024).

A second possibility is that a small, egg-bearing tissue fragment was damaged, lost, or obscured during biopsy processing or slide preparation. Trimming, sectioning, and mounting artefacts can reduce the amount of interpretable tissue on a slide (Chatterjee, 2014). This could affect histological egg detection while leaving the PCR result from the separately collected cytobrush specimen unaffected. The study did not establish that tissue loss or damage occurred, and the absence of visible eggs alone does not show that routine processing destroyed them.

The absence of eggs in examined cervical sections does not establish their absence elsewhere in the genital or urinary tract. Some cervical abnormalities may have other causes, including cervical dysplasia or nonspecific inflammation. Similarly, dipstick hematuria measures heme, and may reflect urinary pathology or genital bleeding. Without urine microscopy or tissue evidence linking individual lesions to eggs, the causes of these findings could not be established (Poggensee et al., 2001; Randrianasolo et al., 2015; CDC, 2024; Sturt et al., 2026).

On digital colposcopy, grainy sandy patches were the most frequent lesion (26.2%), followed by homogeneous yellowish patches (11.2%), consistent with WHO visual diagnostic criteria (WHO, 2015; Sturt et al., 2023). However, binary colposcopy exhibited virtually zero concordance with Dra1 PCR (55.1% agreement; Cohen’s κ = −0.002; p = 1.000), with nearly identical PCR positivity among women with normal (20.6%) and abnormal (20.5%) colposcopic appearances. One possible interpretation is that visual inspection and molecular assays reflect different stages of disease: colposcopy detects chronic macroscopic tissue remodeling, fibrosis, and neovascularization—which may persist for years after worm death or mimic non-schistosomal cervicitis and HPV-related lesions—whereas Dra1 PCR detects DNA under the study’s assay conditions (Sturt et al., 2020; Sturt et al., 2023; Sturt et al., 2026). Consequently, neither modality can serve as a standalone reference standard in endemic settings.

Liquid-based cervical cytology showed ASC-US or worse in 50 of 107 symptomatic women (46.7%) in Mabalako. At the same cytological threshold, Hovland et al. (2010) reported abnormalities in 20 of 301 women (6.6%) with evaluable liquid-based cytology attending gynaecology clinics in Bukavu. Differences in recruitment and clinical case mix limit interpretation of this descriptive comparison. Within the Mabalako cohort, cervical Dra1 PCR positivity did not differ significantly across cytological categories (exploratory p = 0.306), and high-risk HPV genotyping was not performed.

Histopathological evaluation of the 44 colposcopically abnormal cervices revealed a substantial burden of pre-invasive cervical neoplasia, including CIN 1 (45.5%), cases recorded as CIN 2/3 (18.2%), and cases recorded separately as carcinoma in situ (6.8%). Notably, 30.0% of women with CIN 1 and one of three women with carcinoma in situ tested positive for *S. haematobium* Dra1 PCR, although the overall distribution across histological grades did not reach statistical significance. Similar associations between genital schistosome PCR positivity and low-grade cervical dysplasia have been reported in Zambia by Rafferty et al. (Rafferty et al., 2021). Chronic schistosome-induced Th2 inflammation, oxidative stress, and epithelial disruption may facilitate high-risk HPV acquisition and persistence, possibly acting as a biological cofactor in cervical carcinogenesis (Berry et al., 2017; Marchese et al., 2023; Lamberti et al., 2026a). Whether integrating FGS assessment into cervical cancer screening offers clinical benefit in endemic regions deserves formal evaluation.

Cervical Dra1 PCR positivity increased with dipstick hematuria grade (exploratory trend test, p = 0.008), from 9/65 (13.8%) among women with a negative dipstick to 3/4 (75.0%) among those with a 3+ result. Conversely, 29/42 women (69.0%) with a positive dipstick had a negative cervical PCR result. The 3+ category included only four participants. Hemastix detects heme and provides an indirect marker of possible urinary involvement. Menstrual or other genital bleeding can contribute to a positive dipstick result, and bleeding at collection was not recorded (CDC, 2024). These findings describe an association with dipstick hematuria. Urinary egg status was unmeasured.

Studies with paired testing show why urinary egg microscopy and genital PCR can disagree. In Madagascar, 42% of women with negative urine microscopy had at least one genital specimen positive by Schistosoma PCR (Randrianasolo et al., 2015). A positive cervical Dra1 PCR result with negative urine microscopy could reflect genital egg deposition with little or no concurrent urinary egg excretion, or a urinary infection missed because egg output was low or intermittent (Randrianasolo et al., 2015; CDC, 2024; Sturt et al., 2026). Conversely, urine egg positivity with a negative cervical PCR can reflect predominantly urinary involvement, genital deposits outside the sampled area, or a cervical specimen containing too little parasite DNA for detection. In Madagascar and Zambia, some women with eggs detected in urine had negative genital PCR results (Randrianasolo et al., 2015; Sturt et al., 2020). These studies used different genital specimens and PCR assays, so they provide evidence of diagnostic discordance without establishing its frequency for the Mabalako Dra1 assay.

Several methodological limitations warrant consideration. First, the facility-based convenience sample of symptomatic women (N = 107) precludes extrapolating our 20.6% molecular positivity rate to the general asymptomatic female population of Mabalako. Second, ethical restrictions prohibited performing invasive cervical biopsies in women with normal colposcopy (n = 63), introducing partial verification bias that prevents calculating unbiased sensitivity and specificity estimates for histopathology across the entire cohort. Third, the modest sample size constrained statistical power in subgroup comparisons, and high-risk HPV genotyping was not performed, precluding formal multivariable evaluation of FGS–HPV co-infection dynamics. Fourth, no eggs were seen, so no case was confirmed morphologically, and conventional PCR does not quantify parasite load. Fifth, urine microscopy was not performed, and menstrual or genital bleeding at the time of dipstick testing was not recorded. Sixth, questionnaire data on water exposure were collected but not analysed, and HIV status was not documented. Seventh, the single-health-zone recruitment limits generalisability to other endemic areas.

The absence of urine filtration microscopy prevented us from confirming urinary egg excretion, quantifying urinary egg intensity, and estimating agreement or discordance between urinary egg status and cervical Dra1 PCR. It also limited our ability to assess whether urinary egg excretion contributed to the association between cervical PCR positivity and dipstick hematuria. Future paired studies should examine standardized volumes of urine collected on separate days to improve detection of intermittent or low-intensity egg shedding (CDC, 2024; CDC, n.d.). Urine filtration provides a comparator for urinary schistosomiasis. Negative filtration results can still occur in women with genital involvement, so the results should be interpreted alongside genital findings (Randrianasolo et al., 2015; Sturt et al., 2020; Sturt et al., 2026).

## 5. Conclusion

Cervical Dra1 PCR was positive by the study’s band criterion in 22/107 symptomatic women in Mabalako. Agreement with colposcopy was close to chance, and no eggs were visualized in the cytology and directed biopsies examined. The findings identify a case-detection question for reproductive-health services in endemic settings. Future paired studies could evaluate genital and urinary findings alongside other causes of cervical abnormalities before an integrated diagnostic strategy is recommended.

## Supporting information

Gel Documentation Figure

SOP Biopsy Histopathology

SOP Cervical Cytology

SOP Digital Coposcopy

## Data Availability

The anonymized datasets analyzed during the current study are available from the corresponding author upon reasonable academic request.

## Declarations

### Ethics Approval and Consent to Participate

This study was approved by the Ethics Committee of the School of Public Health, University of Kinshasa, Democratic Republic of the Congo (Approval No. ESP/CE/197B/2024). Written informed consent was obtained from all participants prior to enrollment.

### Authors’ Contributions

Jean-Louis Mumbere Katembo: Conceptualization, Data Collection, Formal analysis, Methodology, Writing – original draft, Writing – review & editing.

John Kamwina Kebela: Formal analysis, Methodology, Validation, Writing – review & editing.

Patrick Kahindo Muyayalo: Formal analysis, Methodology, Validation, Writing – review & editing.

Mamy Ngole: Formal analysis, Methodology, Validation, Writing – review & editing.

Mudogo Virima: Formal analysis, Methodology, Validation, Writing – review & editing.

Georges Mvumbi Lelo: Formal analysis, Methodology, Validation, Writing – review & editing.

Bienvenu Massamba Lebwaze: Formal analysis, Methodology, Validation, Writing – review & editing.

Raphael Bulakali Chirimwami: Supervision, Formal analysis, Methodology, Validation, Writing – review & editing.

Johan G. L. Verheyden: Formal analysis, Methodology, Validation, Writing – original draft, Writing – review & editing.

Jérome Boissier: Conceptualization, Supervision, Formal analysis, Methodology, Validation, Writing – original draft, Writing – review & editing.

Celestin Nzanzu Mudogo: Conceptualization, Supervision, Formal analysis, Methodology, Validation, Funding Acquisition, Writing – original draft, Writing – review & editing.

## Acknowledgment

We thank Mr. Tukula Kumbi Ridi and Ntumba Kapuku Marie for their technical support at the Laboratory of Human Genetics, Faculty of Medicine, University of Kinshasa. They worked with Jean Louis Mumbere on the molecular biology experiments under the supervision of Prof. Celestin Nzanzu Mudogo and Prof. Mamy Ngole. We are grateful to the women of Mabalako Health Zone, North Kivu, Democratic Republic of the Congo, who generously gave their time to participate in this study amid ongoing insecurity and conflict.

