## Supplementary material for "Genital Schistosoma DNA detection and cervical abnormalities among symptomatic women in Mabalako, Democratic Republic of the Congo: a cross-sectional study": Gel Documentation Figure

### Slide 1
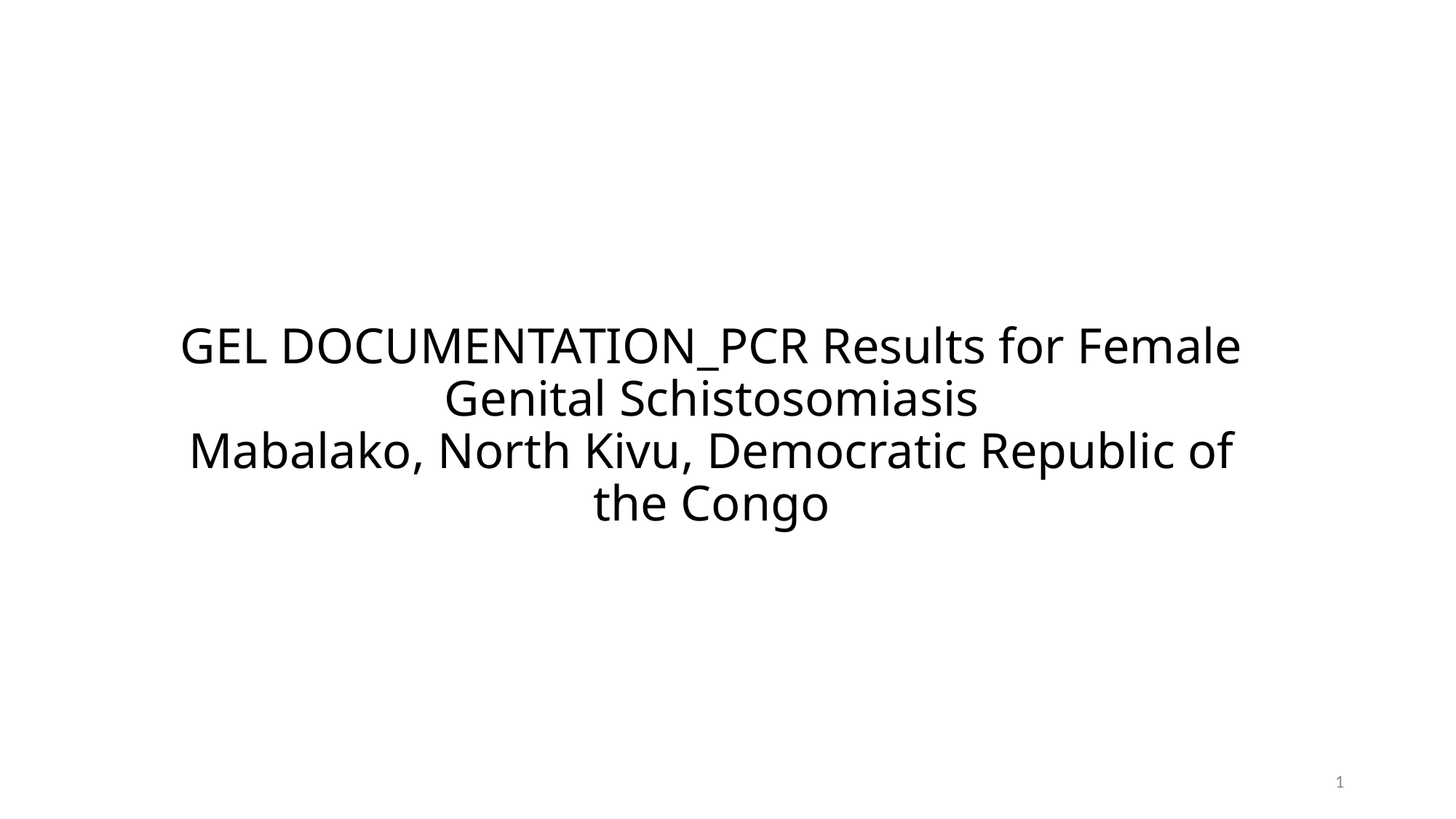

#### GEL DOCUMENTATION_PCR Results for Female Genital Schistosomiasis Mabalako, North Kivu, Democratic Republic of the Congo
1

### Slide 2
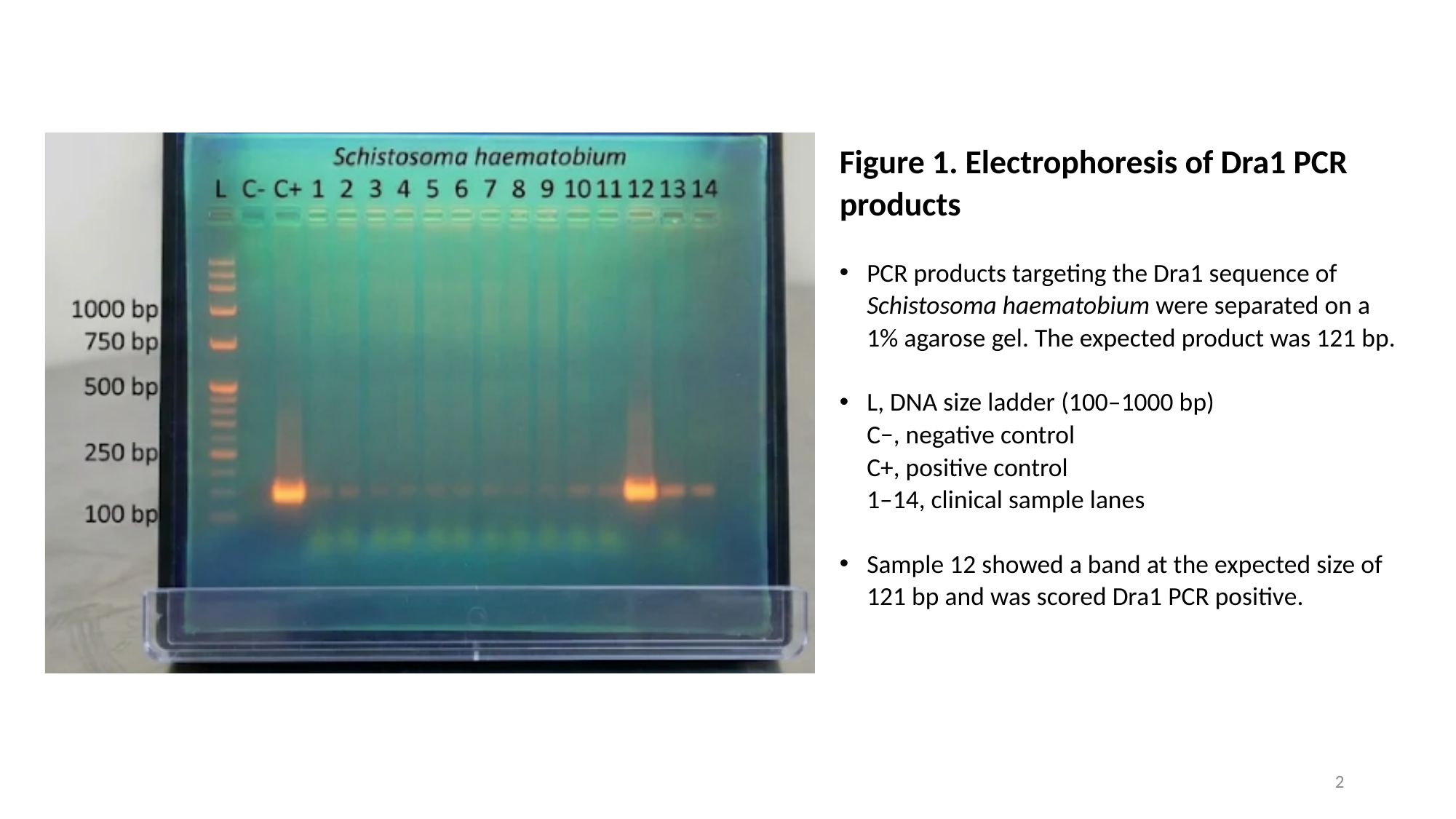

Figure 1. Electrophoresis of Dra1 PCR products
PCR products targeting the Dra1 sequence of Schistosoma haematobium were separated on a 1% agarose gel. The expected product was 121 bp.
L, DNA size ladder (100–1000 bp)
C−, negative control
C+, positive control
1–14, clinical sample lanes
Sample 12 showed a band at the expected size of 121 bp and was scored Dra1 PCR positive.
2

### Slide 3
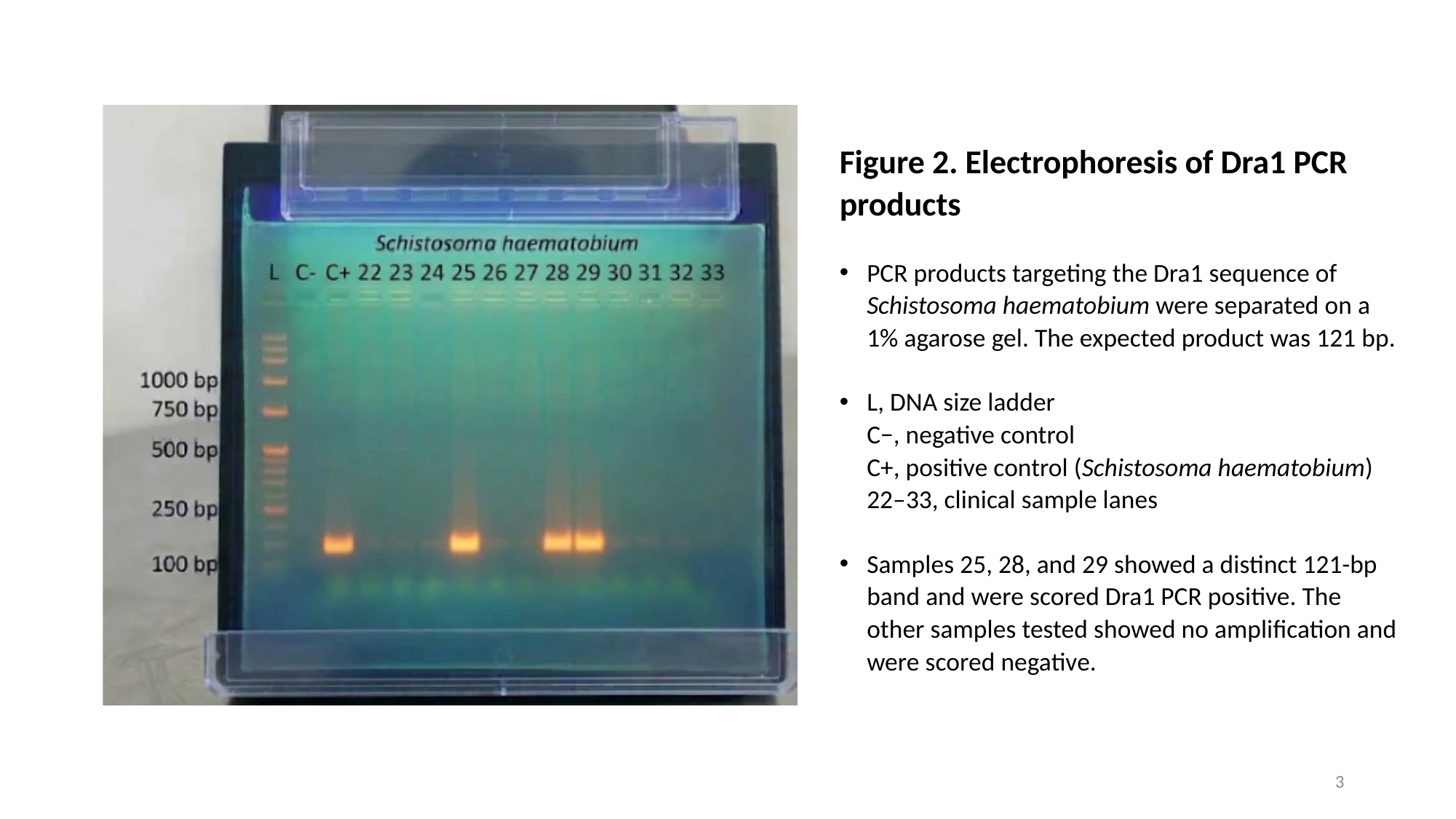

Figure 2. Electrophoresis of Dra1 PCR products
PCR products targeting the Dra1 sequence of Schistosoma haematobium were separated on a 1% agarose gel. The expected product was 121 bp.
L, DNA size ladder
C−, negative control
C+, positive control (Schistosoma haematobium)
22–33, clinical sample lanes
Samples 25, 28, and 29 showed a distinct 121-bp band and were scored Dra1 PCR positive. The other samples tested showed no amplification and were scored negative.
3

### Slide 4
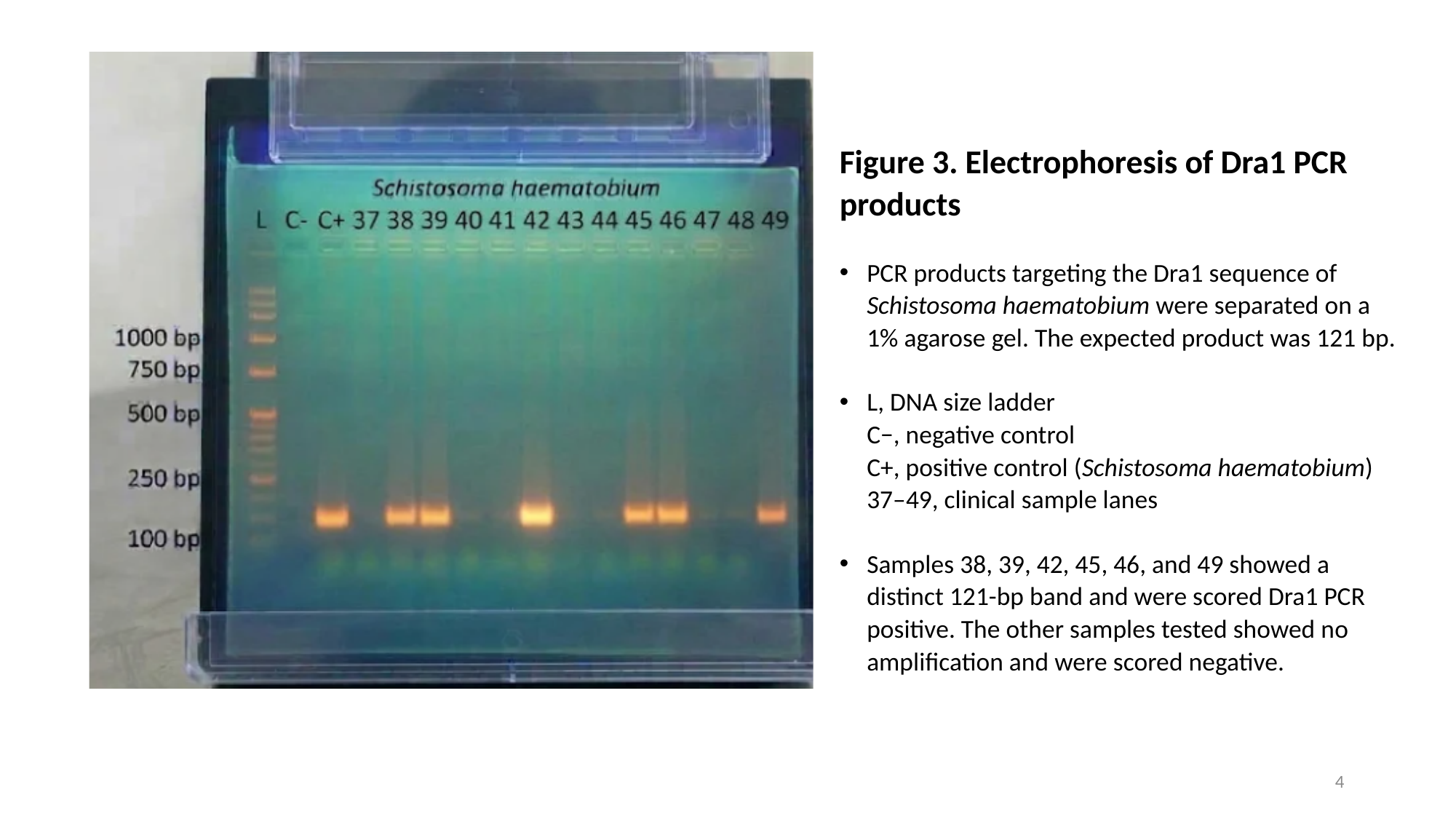

Figure 3. Electrophoresis of Dra1 PCR products
PCR products targeting the Dra1 sequence of Schistosoma haematobium were separated on a 1% agarose gel. The expected product was 121 bp.
L, DNA size ladder
C−, negative control
C+, positive control (Schistosoma haematobium)
37–49, clinical sample lanes
Samples 38, 39, 42, 45, 46, and 49 showed a distinct 121-bp band and were scored Dra1 PCR positive. The other samples tested showed no amplification and were scored negative.
4

### Slide 5
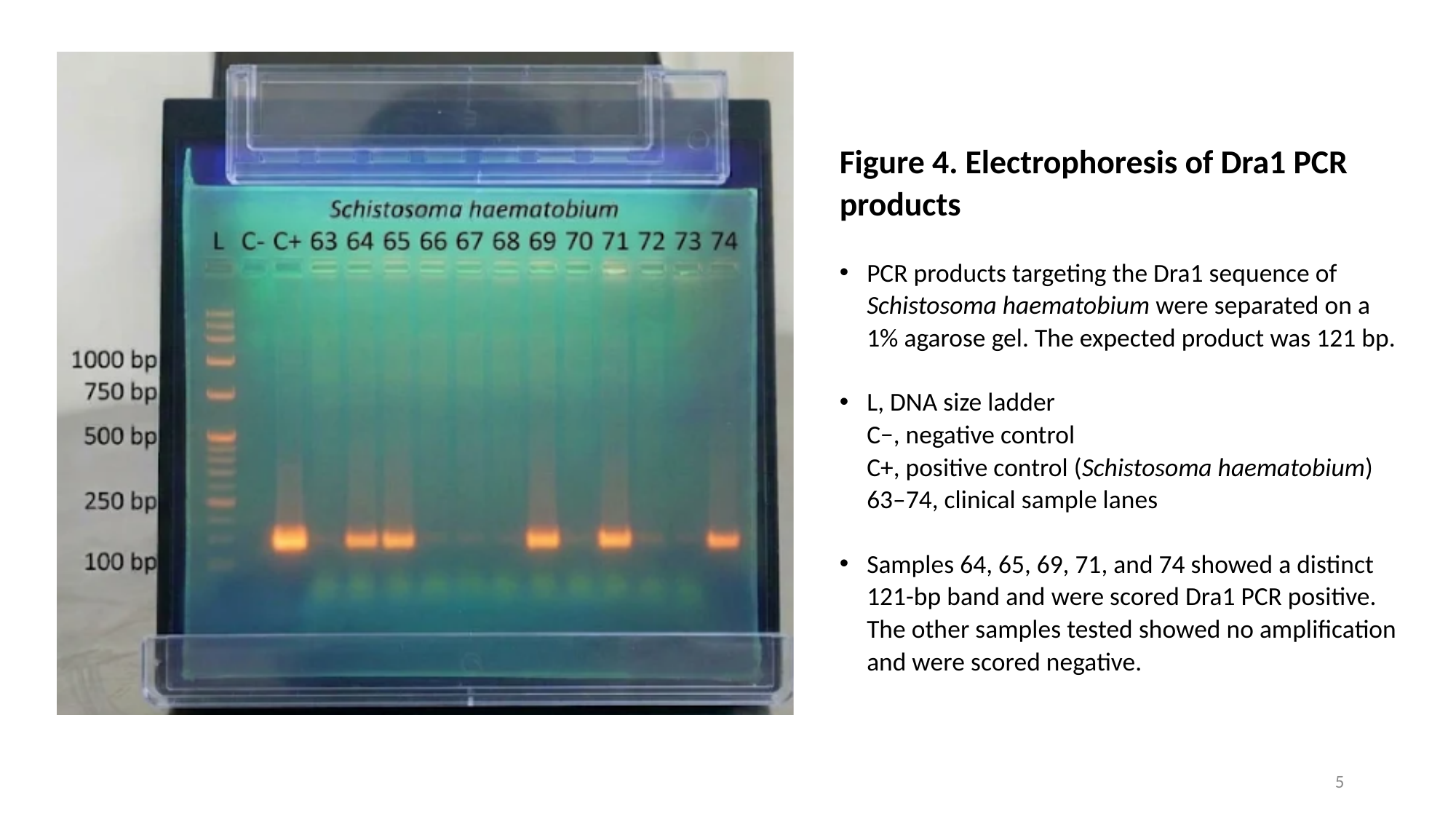

Figure 4. Electrophoresis of Dra1 PCR products
PCR products targeting the Dra1 sequence of Schistosoma haematobium were separated on a 1% agarose gel. The expected product was 121 bp.
L, DNA size ladder
C−, negative control
C+, positive control (Schistosoma haematobium)
63–74, clinical sample lanes
Samples 64, 65, 69, 71, and 74 showed a distinct 121-bp band and were scored Dra1 PCR positive. The other samples tested showed no amplification and were scored negative.
5

### Slide 6
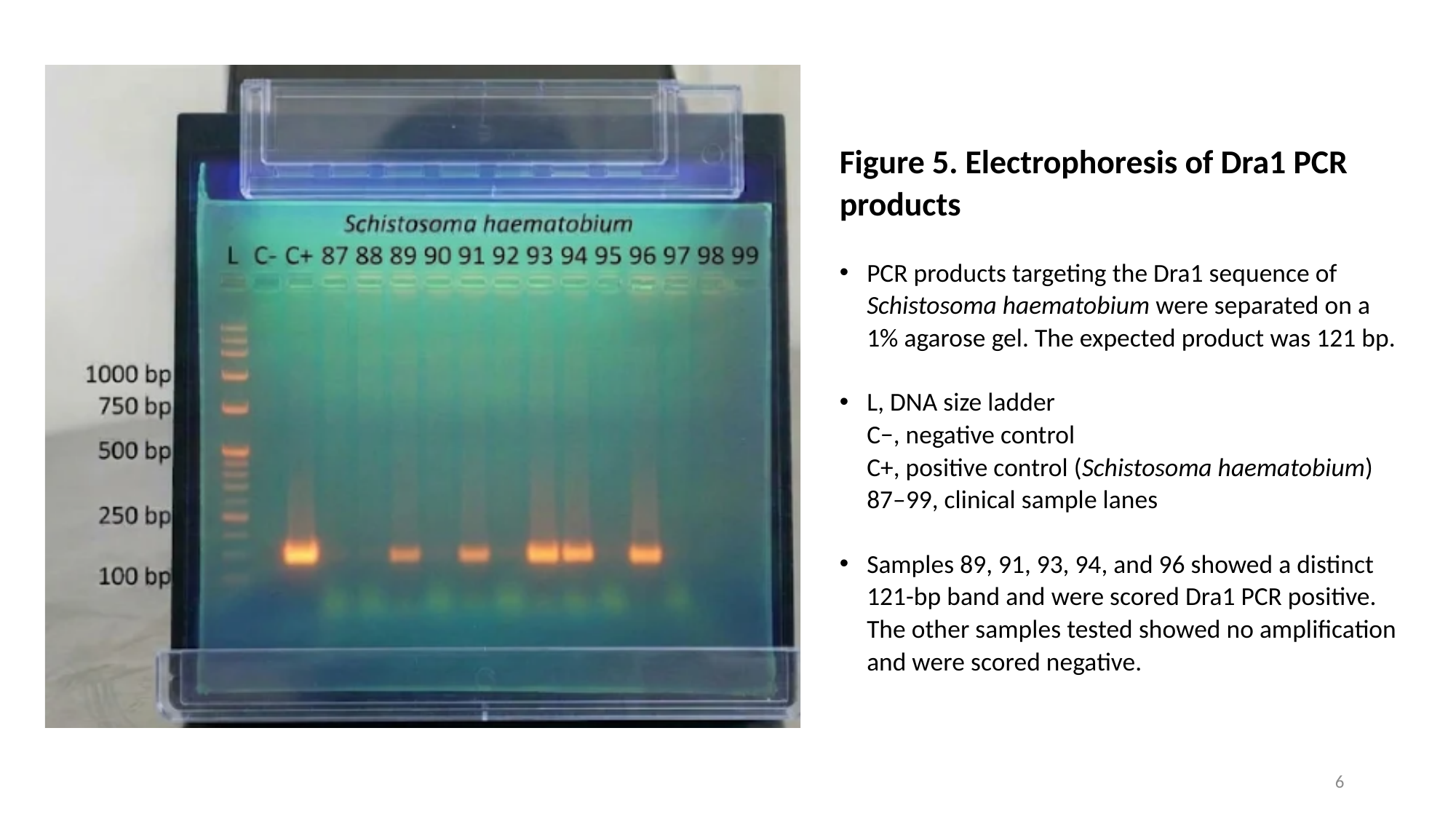

Figure 5. Electrophoresis of Dra1 PCR products
PCR products targeting the Dra1 sequence of Schistosoma haematobium were separated on a 1% agarose gel. The expected product was 121 bp.
L, DNA size ladder
C−, negative control
C+, positive control (Schistosoma haematobium)
87–99, clinical sample lanes
Samples 89, 91, 93, 94, and 96 showed a distinct 121-bp band and were scored Dra1 PCR positive. The other samples tested showed no amplification and were scored negative.
6

### Slide 7
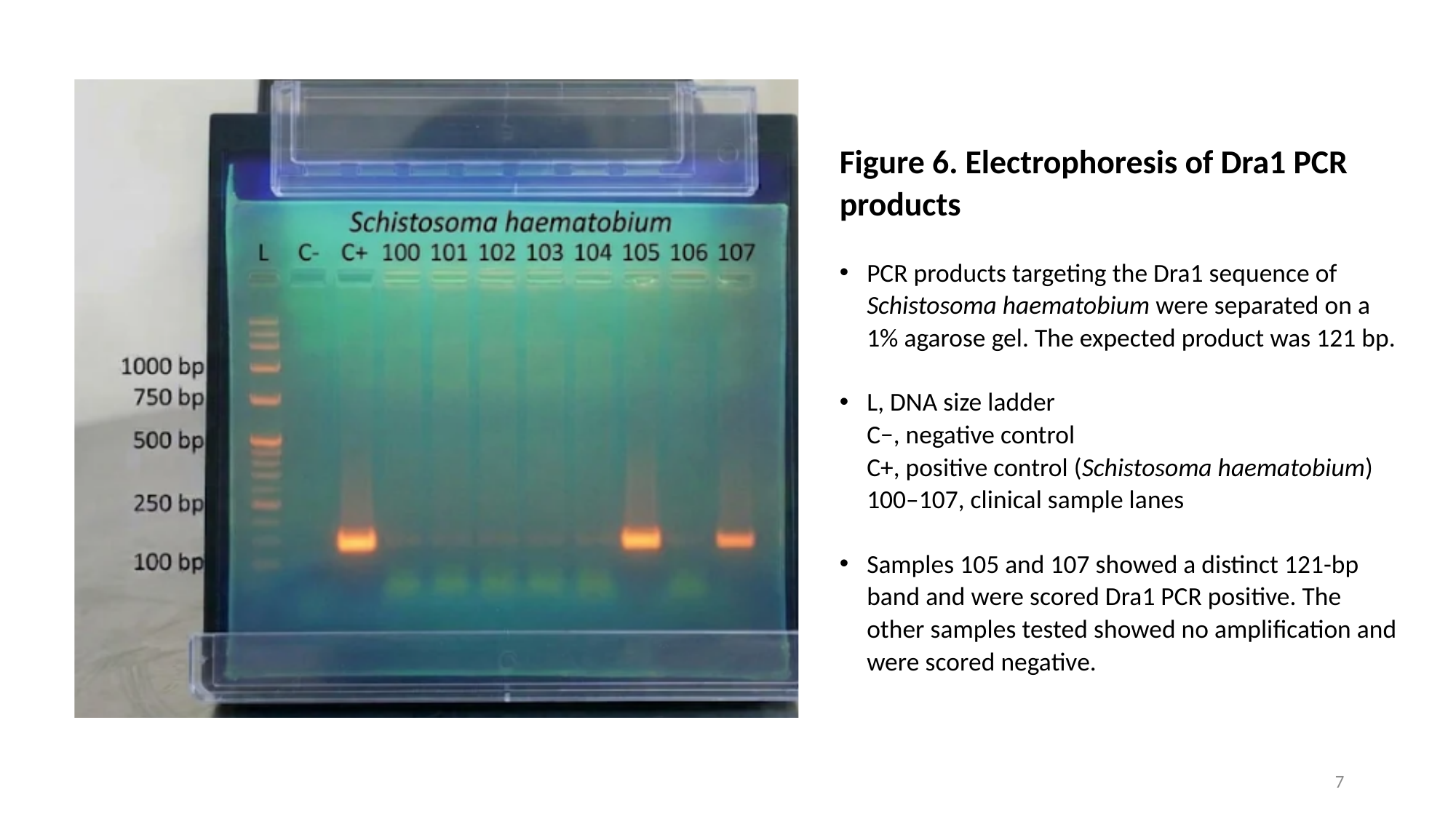

Figure 6. Electrophoresis of Dra1 PCR products
PCR products targeting the Dra1 sequence of Schistosoma haematobium were separated on a 1% agarose gel. The expected product was 121 bp.
L, DNA size ladder
C−, negative control
C+, positive control (Schistosoma haematobium)
100–107, clinical sample lanes
Samples 105 and 107 showed a distinct 121-bp band and were scored Dra1 PCR positive. The other samples tested showed no amplification and were scored negative.
7
