## Supplementary material for "Genital Schistosoma DNA detection and cervical abnormalities among symptomatic women in Mabalako, Democratic Republic of the Congo: a cross-sectional study": SOP Biopsy Histopathology

Standard Operating Procedure

Cervical Biopsy Histopathology for Female Genital Schistosomiasis

SOP-LAB-HISTO-FGS-001

### 1 Purpose and responsibilities

Process cervical biopsies to detect *Schistosoma* spp. eggs and assess for cervical intraepithelial neoplasia (CIN), also termed squamous intraepithelial lesion (SIL). The clinician takes a directed biopsy from the squamocolumnar junction or lesional areas and secures hemostasis. The technician checks the specimen and handles fixation, embedding, sectioning and hematoxylin and eosin (H&E) staining. The laboratory scientist or pathologist interprets the parasitological and histopathological findings and validates the report.

### 2 Safety

Treat specimens as potentially infectious. Wear a laboratory coat, gloves and eye protection, and use the infectious clinical waste stream. Handle 10% buffered formalin under an extraction hood or in a ventilated area because it is toxic and irritating.

### 3 Materials and reagents

Use 10% buffered formalin (recommended fixative-to-tissue volume ratio of approximately 10:1), cassettes, paraffin, a microtome, slides, coverslips, H&E staining reagents and a light microscope with ×10 and ×40 objectives.

### 4 Procedure

Check patient identity, the request form, container integrity and the presence of 10% buffered formalin. Keep the biopsy in fixative. Dehydrate and embed in paraffin. Cut thin sections (3–4 µm) at multiple levels because lesions and eggs may be focal. Stain with H&E and coverslip.

Examine at ×10, then ×40. Inspect the cervical stroma and epithelium for *Schistosoma* eggs. Assess the spine where visible (terminal for *S. haematobium* or lateral for *S. mansoni*), record egg appearance (apparently viable or calcified), and document associated inflammation or granulomas.

Examine the squamous epithelium and squamocolumnar junction for cellular and nuclear atypia, abnormal maturation, atypical mitoses and human papillomavirus-associated cytopathic changes. Classify lesions as low-grade SIL (CIN 1) or high-grade SIL (CIN 2–3) where applicable. Evaluate the epithelial–stromal interface for evidence of invasion.

### 5 Reporting and quality control

Report the presence or absence of *Schistosoma* eggs, their morphology, suspected species, apparent viability and associated inflammation. Report separately the presence or absence of CIN, its grade if present, and any invasive carcinoma. A negative biopsy does not exclude FGS because eggs may be focally distributed. Check H&E staining daily and maintain the microscope according to the laboratory quality system.
