## Supplementary material for "Genital Schistosoma DNA detection and cervical abnormalities among symptomatic women in Mabalako, Democratic Republic of the Congo: a cross-sectional study": SOP Cervical Cytology

Standard Operating Procedure

Liquid Based Cervical Cytology for Female Genital Schistosomiasis

SOP-LAB-CYTO-FGS-001

### 1 Purpose and responsibilities

Prepare and examine Papanicolaou-stained BD SurePath™ thin-layer cervical slides for *Schistosoma* spp. eggs and epithelial abnormalities under the Bethesda System. The specimen collector samples the cervix with the designated brush and detaches the brush head into the vial. The technician checks the specimen and prepares and stains the slide. A cytotechnologist, laboratory scientist or pathologist examines the slide and validates the report according to local responsibilities.

### 2 Safety

Treat specimens as potentially infectious. Wear a laboratory coat, gloves and eye protection, and use the infectious clinical waste stream. Handle alcohols, xylene or its substitute, and stains under an extraction hood or in a ventilated area because these products may be flammable or irritating.

### 3 Materials and reagents

BD SurePath™ vial containing the immersed brush head, BD Density Reagent, conical tubes, sedimentation chambers, BD SurePath™ PreCoat slides, vortex mixer and centrifuge, or BD PrepMate™ and BD PrepStain™ instruments. Use 95% to absolute alcohol, hematoxylin, Orange G (OG-6), EA-50, xylene or substitute, mounting medium, coverslips and a light microscope with ×10 and ×40 objectives.

### 4 Procedure

At receipt, verify patient identity, the request form, vial integrity and the presence of the brush head in the preservative. Vortex the vial for 15–20 seconds to release cells and eggs. Transfer the suspension onto BD Density Reagent and centrifuge according to the manufacturer’s settings to remove mucus and debris. Resuspend the pellet and let it settle in a chamber on a PreCoat slide to form a 13-mm thin-layer spot.

For Papanicolaou staining, hydrate through decreasing alcohol concentrations to water, stain nuclei with hematoxylin, rinse and blue. Dehydrate in 95% alcohol, stain cytoplasm with OG-6 and then EA-50, and rinse in 95% alcohol between baths. Dehydrate in absolute alcohol, clear with xylene or a substitute, and coverslip.

Assess cellularity and the endocervical or transformation zone component under the Bethesda System. Scan the entire 13-mm spot at ×10 and inspect suspected eggs at ×40. Look for oval eggs with a terminal spine (*S. haematobium*, potentially orange, brown or purple) or a lateral spine (*S. mansoni*), and for an inflammatory background, including eosinophils and histiocytes. Look for epithelial abnormalities, including ASC-US, LSIL, HSIL and AGC. Distinguish reactive inflammatory atypia from dysplasia.

### 5 Reporting and quality control

Report specimen adequacy, the presence or absence of *Schistosoma* eggs and the Bethesda interpretation (negative for intraepithelial lesion or malignancy [NILM] or the applicable epithelial cell abnormality category). A negative result does not exclude FGS because eggs are primarily embedded in the stroma and may rarely appear in surface specimens. Check Papanicolaou staining daily, filter stains regularly to reduce carryover between slides, and have positive or equivocal slides reviewed by a second reader.
