## Supplementary material for "Genital Schistosoma DNA detection and cervical abnormalities among symptomatic women in Mabalako, Democratic Republic of the Congo: a cross-sectional study": SOP Digital Coposcopy

Standard Operating Procedure

Digital Colposcopy for Female Genital Schistosomiasis

### 1 Objective and target population

Standardize cervicovaginal colposcopy to identify lesions suggestive of female genital schistosomiasis (FGS), associated with *Schistosoma haematobium*, and guide care. The SOP applies to women of reproductive age exposed to freshwater in endemic areas who present with symptoms or undergo screening. Trained physicians, midwives or nurses perform the examination.

### 2 Preparation and equipment

Use a colposcope or digital camera (initial low magnification, followed by approximately ×15), sterile specula, an examination table, adequate lighting, gloves, sterile gauze or swabs, saline and the WHO colposcopic atlas. The source SOP identifies an IRIS digital colposcope (USA).

Explain the examination, ensure privacy and obtain informed consent. Ask briefly about freshwater exposure, symptoms, medical history and sexually transmitted infections (STIs). Address factors that may prevent adequate inspection, such as heavy bleeding.

### 3 Examination

Position the patient comfortably for a gynecologic examination and ensure adequate lighting. Inspect the vulva and vaginal opening before inserting the speculum. Gently expose the ectocervix, vaginal fornices and vaginal walls. Blot secretions or blood gently with saline to avoid trauma.

Begin at low magnification and increase to approximately ×15. Rotate the speculum to inspect all vaginal walls, the fornices and the cervix. Compare the findings with the WHO atlas and record lesion type and location. Archive images only with consent.

### 4 Findings to document

Grainy sandy patches consist of discrete or clustered yellowish, beige or whitish grains resembling rice grains. Homogeneous yellow sandy patches are sandy-appearing yellow areas without discrete grains at approximately ×15. Rubbery papules are small, firm, rounded or pustule-like beige lesions (approximately 0.3–1.2 mm), found singly or in clusters. Abnormal blood vessels may be circular, branching or irregular in caliber.

STIs and other cervical lesions may resemble FGS, and coinfections may occur. Colposcopy cannot assess lesions above the visible examination field.

### 5 After the examination

Remove the speculum gently, check hemostasis and explain the findings to the patient. Arrange STI or coinfection care or gynecologic follow-up when indicated. Dispose of consumables as infectious clinical waste. Clean and sterilize reusable specula, including by autoclaving as applicable, and disinfect equipment.
